# Generalizability and impact of machine-learned antibiotic treatment rules for children with watery diarrhea in low-resource settings

**DOI:** 10.64898/2026.12.04.26369672

**Authors:** Allison E. Olmsted, Sara Kim, Allison M. Codi, Patricia B. Pavlinac, James A. Platts-Mills, Firdausi Qadri, Richard O. Omore, M. Jahangir Hossain, Jennifer E. Cornick, Samba O. Sow, Farah N. Qamar, Maribel Paredes Olortegui, David Benkeser, Elizabeth Rogawski McQuade

**Author notes:** Corresponding author, address: 1518 Clifton Rd NE Atlanta, GA 30322.

## Abstract

**Background:** Evidence from AntiBiotics for Children with Severe Diarrhea randomized trial suggests some children with watery diarrhea could benefit from antibiotic therapy not indicated by current guidelines, but trial enrollment criteria were restricted to children with malnutrition. We aimed to evaluate generalizability of azithromycin treatment rules learned from this trial to children enrolled in a seven-country diarrhea surveillance study, and to compare such rules with clinician-prescribed treatment decisions.

**Methods:** We applied rules developed in the trial to the observational study using a robust ensemble machine learning-based procedure validated across 10 folds. We defined treatment thresholds as the predicted child-level benefit exceeding a 7% reduction in day 3 diarrhea, 2% reduction in hospitalization or death, and 0.06-unit increase in length-for-age z-score over three months. We compared child-level characteristics and expected benefit by treatment recommendation and prescribed treatment.

**Results:** Children recommended treatment under the learned rule were more likely to have bacterially attributed diarrhea (58% vs. 34%) and more severe stunting (average length-for-age z-score - 1.5 vs. -1.2) compared to children prescribed treatment. Among those recommended for treatment the child-level benefit was a reduction of 5.0% (95% CI 0.2, 9.8), compared to a 1.3% reduction (95% CI -8.9, 6.3) among children prescribed treatment under routine care. We observed no heterogeneity in hospitalization and death or linear growth outcomes.

**Discussion:** With respect to diarrhea duration, trial-learned treatment rules successfully identified children with watery diarrhea who would benefit from antibiotic treatment in a more representative population, while application to longer-term outcomes was less generalizable.

**Summary:** Personalized antibiotic treatment rules may improve outcomes for children with watery diarrhea. Rules developed from an RCT were generalizable to children enrolled in a seven-country diarrheal surveillance study with respect to effects on diarrhea duration, but not longer-term outcomes.

## Introduction

Diarrheal illness is a leading cause of death among children under 5 years of age, a burden borne disproportionately by children residing in low- and middle-income countries (LMICs).^1^ In 2018, 12.9% of diarrheal episodes globally were attributable to *Shigella*, the most common bacterial etiology.^1^ Appropriate antibiotic treatment of bacterially-attributed diarrhea episodes can reduce morbidity and mortality among children.^2^ However, current guidelines recommend treatment only in cases of dysentery,^3^ which misses most cases of bacterial diarrhea. The Etiology, Risk Factors, and Interaction of Enteric Infections and Malnutrition and the Consequences for Child Health and Development (MAL-ED) study found caregivers reported blood in stool for only 10.4% of all bacterial episodes (14.5% among *Shigella* episodes),^4^ thus dysentery alone may be insufficient to detect cases which could benefit from treatment. One strategy to avoid missing these cases is to prescribe antibiotics to all children who present to care with watery diarrhea. However, as universal treatment could contribute to antimicrobial resistance and targeted therapy is needed to limit overuse and improve access to effective antibiotics for children with bacterial episodes of diarrhea.

In LMICs, limited availability of diagnostic testing often leads to empirical use of antibiotics and can result in clinician overprescription.^5,6^ Machine-learning can be used to identify important clinical and child-level factors predictive of improved treatment outcomes, which could guide treatment recommendations using information available at point-of-care. We previously used data from the AntiBiotics for Children with severe Diarrhea (ABCD) randomized trial to develop machine-learned personalized antibiotic treatment rules for children with watery diarrhea based on expected child-level benefits of azithromycin, finding the difference in the effect of azithromycin on day 3 diarrhea between those recommended treatment versus not was an absolute 6.5% (95% CI 1.1, 11.9). The absolute difference in day 90 re-hospitalization or death between those recommended treatment versus not was 1.3% (95% CI -3.4, 0.0), and there was no heterogeneity in the effects on linear growth (Supplemental Figure 1, adapted from Kim et al.).^7^

However, the ABCD trial only enrolled children with some or severe dehydration, moderate wasting, or severe stunting, and excluded adequately nourished children and those with suspected cholera, severe acute malnutrition, or non-diarrheal infections requiring antibiotics, among other criteria.^8^ Given the restrictive enrollment criteria, personalized rules developed in this dataset may not apply to a more broadly representative group of children with watery diarrhea. Furthermore, there is need to assess whether use of machine-learned treatment rules could improve outcomes beyond routine clinical practice. This study aims to assess the generalizability of trial-learned personalized treatment rules by applying ABCD-learned rules to data from children enrolled in the Enterics for Global Health (EFGH) study, a seven-country diarrhea surveillance study, and to compare their performance against clinician-prescribed treatment decisions observed in EFGH.

## Methods

### Study design

Researchers enrolled N=9476 children into the EFGH longitudinal surveillance study between 2022 and 2024.^9^ The study included children 6–35 months of age presenting with acute onset diarrhea (≥3 abnormally loose or watery stools with or without blood in the previous 24 hours) at health facilities in seven countries: Bangladesh, Kenya, Malawi, Mali, Pakistan, Peru, and The Gambia. Clinicians managed diarrheal episodes in accordance with national or international guidelines and provision of routine care. At enrollment, research staff collected clinical history (number of loose stools, dehydration status, vomiting or fever during illness), measures of malnutrition (length- and weight-for-age z-scores, weight-for-length z-score, middle-upper arm circumference), information on comorbidities, demographic information, and fecal samples from all participants. Biospecimens, including whole stools and rectal swabs, underwent pathogen testing by qPCR using the TaqMan Array Card platform.

Researchers followed children for three months, with post-enrollment appointments at four weeks and three months, and collected data on vital status, anthropometric, clinical, and relevant autopsy information. Upon enrollment, researchers provided caregivers with a 14-day diary to record daily child experience of diarrhea. This secondary analysis focuses on three outcomes: (1) ongoing diarrhea on day 3 following enrollment, (2) hospitalization following the enrollment-associated episode or death by day 90, and (3) change in length-for-age z-score (LAZ) between days 0 and 90. Caregivers reported presence of diarrhea on day 3 and hospitalization or death by day 90 via diary or at follow-up. Researchers measured length and weight at each follow-up according to WHO standard procedures,^10^ and used these measures to calculate LAZ using WHO Child Growth Standards.^11^

To explore treatment effects among diarrheal episodes not currently indicated for antibiotics, the analytic subset included n=8515 children with watery diarrhea. We considered children treated if clinicians prescribed them one of four WHO-recommended antibiotics (azithromycin, ciprofloxacin, ceftriaxone, or pivmecillinam) during the enrollment visit or at discharge, and untreated if they received other antibiotics or no antibiotics. We excluded children with dysentery or who received pre-enrollment antibiotics. For children with culture-positive results for *Shigella,* indicating changes in clinical management, research staff administered antibiotics at a light contact visit 3–5 days after enrollment. We excluded children from the analysis with respect to day 3 diarrhea if clinicians prescribed antibiotics exclusively at a light contact visit and considered these children treated with respect to day 90 outcomes.

### Development of personalized treatment rules

We previously developed ABCD-learned personalized treatment rules using a robust ensemble machine learning-based procedure validated across 10 folds. These rules estimated the expected benefit of azithromycin to a child (e.g., additive risk reduction), given enteric pathogen quantities, clinical symptoms, measures of baseline malnutrition, and sociodemographic variables.^7^ We estimated benefits with respect to three outcomes: day 3 diarrhea, day 90 hospitalization or death, and day 90 change in LAZ. We used the machine learning algorithm Super Learner to combine predictions from a library of candidate regression models into an optimally weighted ensemble model to estimate nuisance parameters, and estimated conditional treatment effects using an augmented inverse probability of treatment weighting (AIPW) estimator.^7,12^ From these effect estimates, we derived treatment rules that were validated in held-out samples.

In this study, we assess the generalizability of treatment effects by applying ABCD-learned rules to EFGH enrolled children (Table 1). We defined treatment thresholds in the observational study when the child-level expected treatment benefit exceeded the threshold with respect to each outcome: 7% reduction in risk of day 3 diarrhea, 2% reduction in hospitalization or death, and 0.06-unit increase in LAZ. We based outcome-specific cut-offs on a clinically relevant expected benefit and such that the proportion of children recommended treatment (expected 30–45%) was likely to be acceptable considering concerns of antibiotic overuse and risks of antibiotic resistance.^7^ To evaluate sensitivity to the clinical threshold for treatment decisions, we varied treatment thresholds for each rule (5–8% reduction in day 3 diarrhea, 1–3% reduction in hospitalization or death, and 0.05–0.07 units increase in LAZ). We evaluated heterogeneity in the proportion of children recommended treatment and the average benefit of treatment among those recommended treatment for each threshold. To provide a benchmark reflecting the conventional expectation that in-sample-derived rules would outperform externally transported ones, we used the same procedure as ABCD-learned rules to develop de novo personalized rules in EFGH.^7^

**Table 1.** Key differences between Antibiotics for Children with Diarrhea (ABCD) and Enterics for Global Health (EFGH) studies.

| **ABCD Trial:** Randomized controlled trial for azithromycin to treat acute watery diarrhea (The ABCD Study Team, 2020) |  |  |  |
|---|---|---|---|
| **Inclusion** | **Exclusion** | **Treatment** | **Outcomes** |
| • Children ages 2–23 months, presenting to care with acute watery diarrhea<br>• Some/severe dehydration, moderate wasting, or severe stunting | • Suspected cholera<br>• Severe acute malnutrition<br>• Other infections requiring antibiotics | • 3-day azithromycin course versus placebo, randomized 1:1 and directly observed | • Day 3 diarrhea<br>• Day 90 re-hospitalization or death<br>• Day 90 change in length-for-age z-score |
| **EFGH Study:** Facility-based surveillance study to establish incidence and consequences of *Shigella* diarrhea (Atlas et al., 2024) |  |  |  |
| **Inclusion** | **Exclusion** | **Treatment** | **Outcomes** |
| • Children ages 6–35 months, presenting to care with acute diarrhea | • No clinical exclusion | • Clinician-determined WHO-recommended antibiotics | • Same as ABCD |

### Statistical analysis

We summarized treatment, demographic, and clinical characteristics at baseline using descriptive statistics. To represent the effect of a policy under which all children with watery diarrhea receive antibiotic prescriptions compared to the scenario of no treatment (i.e., no treatment beyond current WHO guidelines), we estimated the average antibiotic treatment effect for all-WHO recommended antibiotics combined, and separately for azithromycin, ciprofloxacin, and ceftriaxone. We did not estimate average treatment effects for pivmecillinam due to the low number of children treated with this drug.

In addition, we compared three targeted antibiotic treatment scenarios: (1) the application of ABCD-learned personalized treatment rules to EFGH (ABCD-learned effects), (2) treatment according to routine care provided in EFGH (clinician-prescribed effects), and (3) de novo personalized treatment rules derived within EFGH (EFGH-learned effects).

For each targeted scenario, we described child-level characteristics by treatment recommendation or clinician prescription. Because we implemented machine-learned rules across five seeds, we presented the distribution of characteristics based on treatment recommendation from the seed with the median expected child-level benefit for ABCD-learned and EFGH-learned rules. We estimated the average proportion of children in EFGH recommended or prescribed treatment specific to each outcome, and the expected child-level benefit within treatment groups. We presented effects as a risk difference or change in LAZ units by recommended or prescribed treatment status with 95% CI.

In a sensitivity analysis, we restricted the EFGH analytic cohort by ABCD enrollment criteria to assess if ABCD-learned rules performed better in a population more similar to that of the trial. We reported differences in results between defined treatment thresholds for ABCD- and EFGH-learned rules in supplemental materials, as these variations did not affect the primary results (Supplemental Figures 2 and 3).

## Results

### Antibiotic treatment and characteristics at baseline

Among N=8515 children with watery diarrhea in the EFGH analytic sample, clinicians prescribed WHO-recommended antibiotics to n=2412 (28.3%). Prescribed antibiotics included azithromycin (n = 1673, 19.6%), ciprofloxacin (n = 448, 5.3%), ceftriaxone (n = 372, 4.4%), and pivmecillinam (n=14, 0.2%) (Figure 1). An additional 140 children received antibiotic prescriptions at a light contact visit soon after enrollment and the proportions of antibiotics were similar. The average age of children was 15.6 (SD 7.4) months and 3868 (45.4%) were female (Supplemental Table 1). Over a quarter (27.8%) had bacterially attributable diarrhea, and 17.0% had diarrhea attributed to *Shigella*. The mean length-for-age, weight-for-age, and weight-for-length z-scores were -1.20 (SD 1.2), -1.06 (SD 1.3), and -0.59 (SD 1.3), respectively.

**Figure 1.**
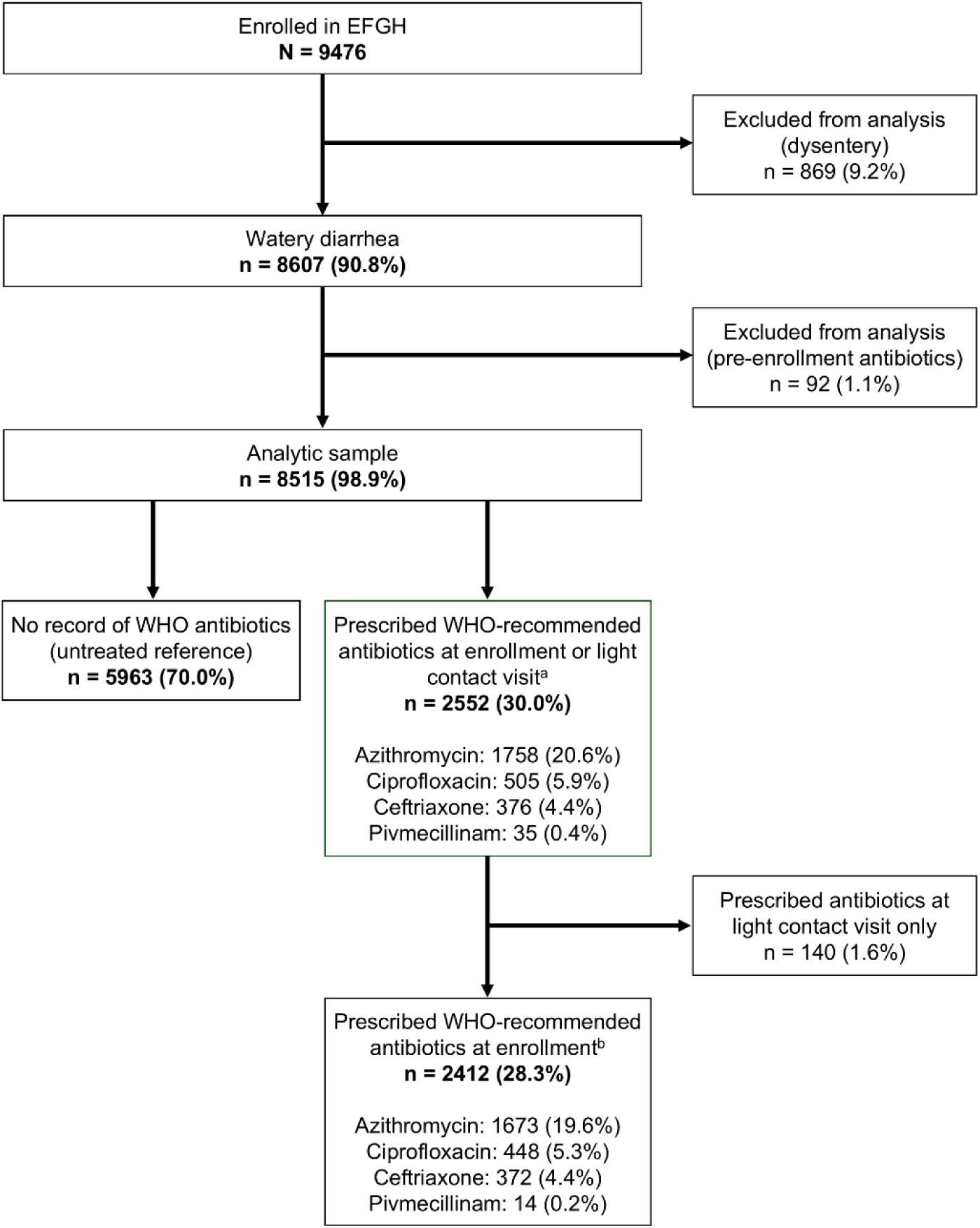
Development of EFGH analytic sample used to assess generalizability of ABCD-learned rules. Alt text: Among 8607 total children with watery diarrhea enrolled in Enterics for Global Health (EFGH), n=8515 were included in the analysis to assess the generalizability of personalized treatment rules developed in AntiBiotics for Children with severe Diarrhea (ABCD). Clinician-prescribed administration of WHO-recommended antibiotics within EFGH is described by timepoint. ^a^Children prescribed WHO-recommended antibiotics at enrollment or light contact visit (3–5 days following enrollment) were considered treated for outcomes of day 90 hospitalization or death and change in length-for-age z-score (n=2552). ^b^Children prescribed antibiotics at enrollment were considered treated for the day 3 diarrhea outcome (n=2412). Proportions of prescribed antibiotics exceed 100% due to multiple administration.

### Comparison of child-level characteristics by personalized rule recommendation or clinician prescribed treatment

Among N=8375 children included in the analyses for day 3 diarrhea, the ABCD-learned rule recommended treatment to fewer children (24%) compared to clinician prescriptions (30%) or the EFGH-learned treatment recommendation (35%) (Table 2). Relative to clinician prescription and the EFGH-learned rule, children recommended treatment by the ABCD-learned rule were more likely to have bacterially attributed diarrhea (53%) and *Shigella* bacterial etiology (69%), be older (mean 18.8 months, SD 7.8), and to have greater stunting and underweight (mean LAZ -1.52, mean weight-for-age z-score -1.46). Clinician prescriptions for antibiotics in EFGH were more prevalent in Bangladesh and Mali (84% and 59% of children prescribed treatment, respectively), and less prevalent in Malawi, Peru, and The Gambia (<5% prescribed treatment at each site), compared to children recommended treatment under the ABCD-learned or EFGH-learned rules. Children prescribed treatment were also from higher wealth quintiles. Clinicians prescribed treatment to 57% of children in the highest wealth quintile, compared to 17% and 45% under ABCD-learned and EFGH-learned rules, respectively. Characteristics of children recommended treatment under the EFGH-learned rule fell inconsistently between those recommended treatment under the ABCD-learned rule and those prescribed treatment by clinicians. Descriptive characteristics by machine-learned personalized treatment recommendation and clinician-prescribed treatment with respect to day 90 hospitalization or death and change in LAZ are presented in Supplementary Tables 2 and 3.

**Table 2.** Characteristics of children with watery diarrhea enrolled in Enterics for Global Health (EFGH) multicenter surveillance study, by machine-learned personalized treatment rule recommendations or clinician-prescribed antibiotic treatment for day 3 diarrhea (N=8375)^a^.

|  | **ABCD-Learned Rules<sup>b</sup>** |  | **Clinician-prescribed antibiotic treatment** |  | **EFGH-Learned Rules<sup>b</sup>** |  |
|  | **Not Recommended<br>(n=6325, 76%)**<br>N (Col %); Mean (SD) | **Recommended<br>(n=2050, 24%)**<br>N (Col %); Mean (SD) | **Untreated<br>(n=5963, 70%)**<br>N (Col %); Mean (SD) | **Treated<br>(n=2412, 30%)**<br>N (Col %); Mean (SD) | **Not Recommended<br>(n=5438, 65%)**<br>N (Col %); Mean (SD) | **Recommended<br>(n=2937, 35%)**<br>N (Col %); Mean (SD) |
|---|---|---|---|---|---|---|
| **Bacterially attributed diarrhea** | 1050 (47%) | 1196 (53%) | 1428 (64%) | 818 (36%) | 1110 (49%) | 1136 (51%) |
| **Bacterial etiology** |  |  |  |  |  |  |
| *Aeromonas* | 2 (100%) | 0 (0%) | 1 (50%) | 1 (50%) | 1 (50%) | 1 (50%) |
| *Campylobacter jejuni/C. coli* | 148 (83%) | 31 (17%) | 92 (51%) | 87 (49%) | 100 (56%) | 79 (44%) |
| *Salmonella* | 38 (54%) | 33 (46%) | 44 (62%) | 27 (38%) | 37 (52%) | 34 (48%) |
| *Shigella*/EIEC | 417 (31%) | 913 (69%) | 838 (63%) | 492 (37%) | 586 (44%) | 744 (56%) |
| ST-ETEC | 483 (57%) | 359 (43%) | 553 (66%) | 289 (34%) | 390 (46%) | 452 (54%) |
| Typical EPEC (*bfpA*) | 64 (63%) | 38 (37%) | 56 (55%) | 46 (45%) | 80 (78%) | 22 (22%) |
| *Vibrio cholerae* | 27 (45%) | 33 (55%) | 24 (40%) | 36 (60%) | 40 (67%) | 20 (33%) |
| **Age (months)** | 14.4 (6.9) | 18.8 (7.8) | 15.7 (7.4) | 15.1 (7.4) | 15.7 (7.5) | 15.2 (7.1) |
| **Female sex** | 2913 (76%) | 895 (24%) | 2721 (71%) | 1087 (29%) | 2271 (60%) | 1537 (40%) |
| **Study site** |  |  |  |  |  |  |
| Bangladesh | 816 (74%) | 282 (26%) | 176 (16%) | 922 (84%) | 515 (47%) | 583 (53%) |
| Kenya | 1138 (90%) | 132 (10%) | 1071 (84%) | 199 (16%) | 1014 (80%) | 256 (20%) |
| Malawi | 1013 (80%) | 259 (20%) | 1245 (98%) | 27 (2.1%) | 869 (68%) | 403 (32%) |
| Mali | 985 (75%) | 336 (25%) | 536 (41%) | 785 (59%) | 958 (73%) | 363 (27%) |
| Pakistan | 809 (64%) | 462 (36%) | 864 (68%) | 407 (32%) | 691 (54%) | 580 (46%) |
| Peru | 836 (87%) | 122 (13%) | 933 (97%) | 25 (2.6%) | 660 (69%) | 298 (31%) |
| The Gambia | 728 (61%) | 457 (39%) | 1138 (96%) | 47 (4.0%) | 731 (62%) | 454 (38%) |
| **SES quintile** |  |  |  |  |  |  |
| First | 1029 (77%) | 316 (23%) | 1128 (84%) | 217 (16%) | 749 (56%) | 596 (44%) |
| Second | 1556 (65%) | 839 (35%) | 1927 (80%) | 468 (20%) | 1516 (63%) | 879 (37%) |
| Third | 1809 (78%) | 520 (22%) | 1659 (71%) | 670 (29%) | 1727 (74%) | 602 (26%) |
| Fourth | 1322 (84%) | 247 (16%) | 934 (60%) | 635 (40%) | 1041 (66%) | 528 (34%) |
| Fifth | 609 (83%) | 128 (17%) | 315 (43%) | 422 (57%) | 405 (55%) | 332 (45%) |
| **No. children <5 years in household** | 2.4 (2.3) | 2.8 (2.6) | 2.5 (2.5) | 2.3 (2.2) | 2.4 (2.3) | 2.5 (2.7) |
| **Mother’s education level** |  |  |  |  |  |  |
| Less than secondary school or Koranic school only | 3113 (72%) | 1235 (28%) | 3050 (70%) | 1298 (30%) | 3047 (70%) | 1301 (30%) |
| Some secondary school or higher | 3212 (80%) | 815 (20%) | 2913 (72%) | 1114 (28%) | 2391 (59%) | 1636 (41%) |
| **Source of household drinking water** |  |  |  |  |  |  |
| Improved | 5879 (75%) | 1985 (25%) | 5519 (70%) | 2345 (30%) | 5048 (64%) | 2816 (36%) |
| Unimproved | 155 (83%) | 32 (17%) | 166 (89%) | 21 (11%) | 139 (74%) | 48 (26%) |
| Surface water | 291 (90%) | 33 (10%) | 278 (86%) | 46 (14%) | 251 (77%) | 73 (23%) |
| **Household sanitation level** |  |  |  |  |  |  |
| Improved | 5115 (75%) | 1747 (25%) | 4611 (67%) | 2251 (33%) | 4393 (64%) | 2469 (36%) |
| Unimproved | 1199 (80%) | 302 (20%) | 1342 (89%) | 159 (11%) | 1035 (69%) | 466 (31%) |
| Open defecation | 11 (92%) | 1 (8.3%) | 10 (83%) | 2 (17%) | 10 (83%) | 2 (17%) |
| **Length-for-age z-score** | -1.09 (1.2) | -1.52 (1.2) | -1.20 (1.2) | -1.19 (1.2) | -1.20 (1.2) | -1.18 (1.2) |
| **Weight-for-age z-score** | -0.93 (1.2) | -1.46 (1.3) | -1.00 (1.2) | -1.21 (1.2) | -1.06 (1.3) | -1.07 (1.2) |
| **Weight-for-length z-score** | -0.49 (1.2) | -0.90 (1.4) | -0.51 (1.3) | -0.80 (1.2) | -0.58 (1.3) | -0.62 (1.3) |
| **Middle-upper arm circumference** | 14.0 (1.2) | 13.7 (1.3) | 14.1 (1.3) | 13.6 (1.2) | 14.0 (1.3) | 13.9 (1.3) |
| **Comorbid condition** | 2309 (79%) | 621 (21%) | 2455 (84%) | 475 (16%) | 2178 (74%) | 752 (26%) |
| **No. loose stools in previous 24 h** | 6.1 (2.9) | 6.1 (3.2) | 5.7 (2.4) | 7.0 (3.9) | 5.6 (2.4) | 7.0 (3.7) |
| **Dehydration status** |  |  |  |  |  |  |
| None | 4514 (71%) | 1802 (29%) | 4324 (68%) | 1992 (32%) | 3948 (63%) | 2368 (37%) |
| Some | 1765 (89%) | 228 (11%) | 1606 (81%) | 387 (19%) | 1443 (72%) | 550 (28%) |
| Severe | 46 (70%) | 20 (30%) | 33 (50%) | 33 (50%) | 47 (71%) | 19 (29%) |
| **Vomit during illness** | 3082 (96%) | 135 (4.2%) | 2358 (73%) | 859 (27%) | 2450 (76%) | 767 (24%) |
| **Fever during illness** | 3656 (78%) | 1024 (22%) | 3445 (74%) | 1235 (26%) | 3152 (67%) | 1528 (33%) |
| **Rotavirus season** | 2751 (79%) | 723 (21%) | 2581 (74%) | 893 (26%) | 2360 (68%) | 1114 (32%) |

<sup>a</sup>There were N=8375 children in the analytic cohort who received WHO-recommended antibiotics at enrollment, excluding n=140 children who received antibiotics at light-contact visit only.
<sup>b</sup>Treatment recommendation is based on the median of five seeds for ABCD-learned and EFGH-learned treatment rules for day 3 diarrhea.

### Treatment effects

The average treatment effect for WHO-recommended antibiotics was an absolute 2.0% reduction (95% CI 0.4, 4.3) in day 3 diarrhea, 0.5% increase (95% CI -0.5, 1.4) in day 90 hospitalization or death, and a 0.01-unit increase (95% CI 0.0, 0.03) in day 90 LAZ. These effects did not differ substantially between combined WHO-recommended antibiotics, azithromycin, or ciprofloxacin treatment categories with respect to day 3 diarrhea (range 2.0– 3.4% absolute reduction), but average treatment effects for ceftriaxone produced an absolute increase of 0.6% (95% CI -2.1, 3.4) in day 3 diarrhea (Supplemental Figure 4).

For day 3 diarrhea, the average benefit of the ABCD-learned treatment rule was an absolute reduction of 1.2% (95% CI 0.0, 2.5). The child-level benefit among children recommended for treatment under the ABCD-learned rule was a reduction of 5.0% (95% CI 0.2, 9.8), compared to a reduction of 1.1% (95% CI -3.8, 1.6) among those not recommended, and the absolute difference between these groups was -3.9% (95% CI -9.4, 1.7) (Figure 2, Supplemental Table 4). Children prescribed treatment under routine care had an average reduction in risk of day 3 diarrhea of 1.3% (95% CI -8.9, 6.3), compared to an expected reduction of 2.3% (95% CI 0.6, 4.0) among children not prescribed treatment. The corresponding absolute difference in treatment benefit between children prescribed antibiotic treatment and not was 1.0% (95% CI - 6.8, 8.8) for risk of day 3 diarrhea. The EFGH-learned personalized treatment rule did not distinguish between children who benefited from treatment and those who did not with respect to day 3 diarrhea, as the average absolute difference between treatment benefit among those recommended treatment and not was -0.4% (95% CI -9.6, 8.8).

**Figure 2.**
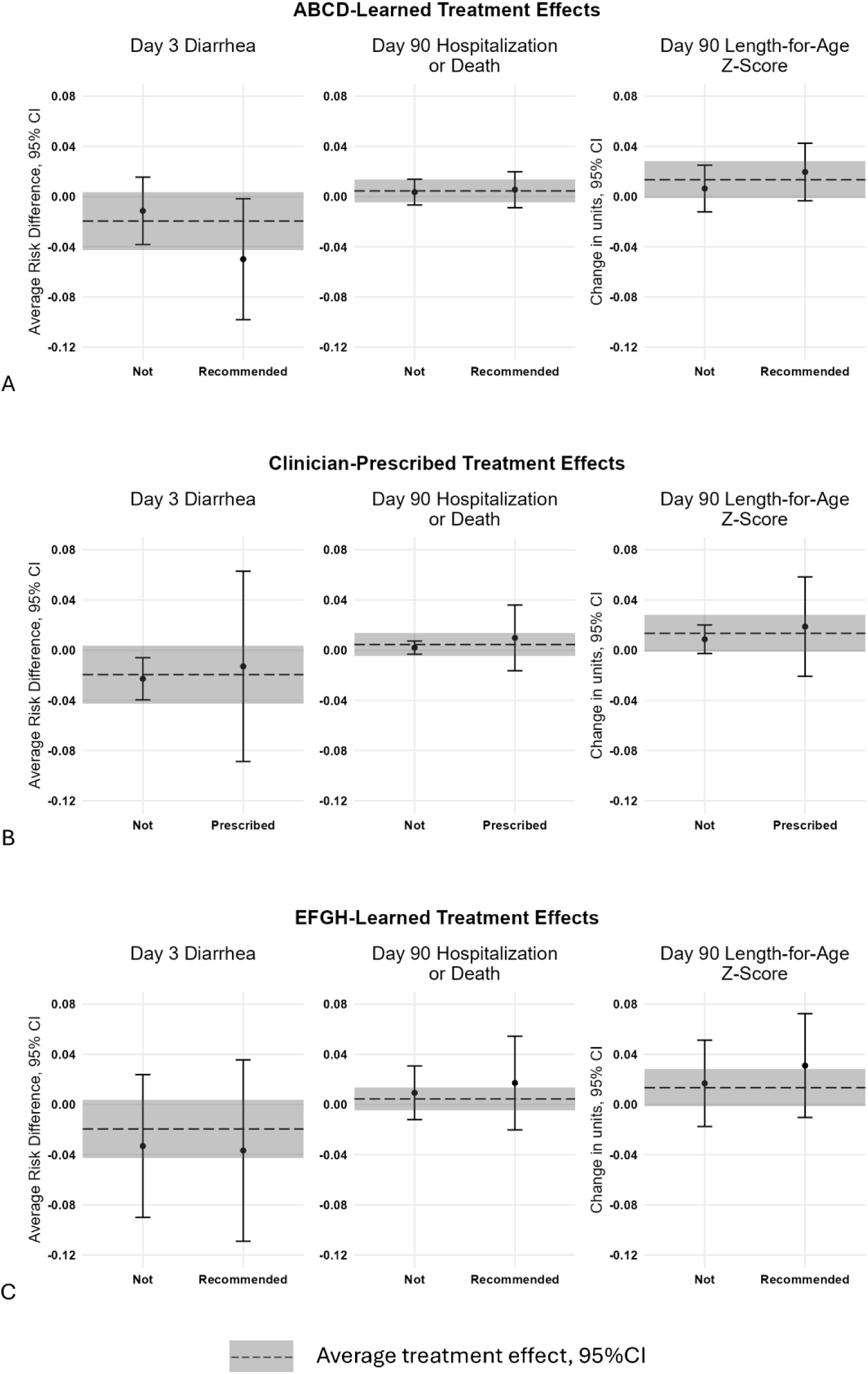
Average antibiotic treatment effects in EFGH under machine-learned personalized treatment rules and clinician-prescribed treatment. **Alt text:** For ABCD-learned rules (A), clinician-prescribed treatment decisions (B) and EFGH-learned rules (C), the average child-level expected benefit is estimated as a risk difference for those recommended or prescribed treatment, and those not recommended or not prescribed treatment. Average treatment effects (dashed lines) with 95% confidence intervals (gray bands) are depicted in each panel. Absolute differences between treatment groups or children prescribed treatment versus not are located in Supplemental Table 3.

For day 90 hospitalization or death and change in LAZ, treatment effects were similar among treatment subgroups for machine-learned personalized rules and clinician prescription (Figure 2, Supplemental Table 4).

### Sensitivity analyses

We restricted the EFGH analytical cohort to align with ABCD trial enrollment criteria, resulting in 2780/8375 (33.2%) children included for the day 3 diarrhea outcome and 2827/8515 (33.2%) children included for analyses of day 90 outcomes. Among this restricted cohort, the absolute difference in effect between children recommended and not recommended treatment under the ABCD-learned rule was -7.9% (95% CI -16.3, 0.5) for day 3 diarrhea (Supplemental Figure 5). The difference in day 90 change in LAZ was 0.04 units (95% CI -0.02, 0.10), and no heterogeneity was detected for day 90 hospitalization or death.

## Discussion

Establishing the generalizability of antibiotic treatment rules developed in controlled settings to broader populations and comparing these rules to routine clinical practice are important steps towards improving guidance for clinical decision making. In this study, the ABCD-learned treatment rule successfully identified children in EFGH who would benefit from antibiotic treatment with respect to diarrhea duration. This suggests opportunities for using treatment recommendation systems to prioritize treatment for children most likely to benefit among those not currently indicated. Relative to a universal treatment strategy, a personalized approach may also balance expanding access with mitigating antibiotic resistance.

With respect to day 3 diarrhea, the ABCD-learned rule better identified children who benefited from antibiotic treatment compared to clinician-prescribed treatment decisions. Under clinician prescription, we estimated greater benefit among children not prescribed treatment compared to those who were. Correspondingly, the ABCD-learned treatment rule more frequently recommended treatment to children with bacterially-attributed diarrheal illness, contributing to evidence that machine-learned rules may be successful when applied in clinical settings.^13^ However, we observed no heterogeneity in ABCD-learned treatment effects for day 90 hospitalization or death, suggesting either the treatment effects or the rule itself did not generalize, or both. In fact, none of the machine-learned rules, nor clinician decisions, identified children who benefited with respect to hospitalization or death, consistent with an absence of treatment effect heterogeneity for this outcome in EFGH. Surprisingly, while the ABCD-learned rule identified no heterogeneity in treatment effects for linear growth among children enrolled in ABCD, it did identify children with a larger expected benefit to growth in an EFGH cohort restricted by trial criteria. Importantly, comparisons between treatment effects across treatment rules were limited by imprecise estimates.

EFGH-learned rules did not perform better relative to ABCD-learned rules despite their derivation within the same source population. The lack of heterogeneity between treatment subgroups for EFGH-learned rules could be a result of residual confounding by indication in these observational data, which may be strongest for the death and re-hospitalization and growth outcomes. The proportion of children prescribed antibiotics varied by country site and child-level baseline characteristics, indicating the determinants of antibiotic prescribing are complex and may not be fully captured by the data. However, the ABCD-learned rule for day 3 diarrhea identified children who would benefit with respect to this outcome, suggesting treatment effects estimated in the randomized trial may generalize sufficiently.

That ABCD-learned treatment rules better identified heterogeneity with respect to clinician prescription for day 3 diarrhea may not be surprising given the strong association of this proximal outcome with diarrhea etiology, and future research may compare performance against a rule restricted to information routinely available at point-of-care.^2^ Conversely, the lack of heterogeneity identified for longer-term outcomes could reflect a broader diversity of determinants which vary more significantly across settings, such as differences in circulating pathogen etiology and baseline nutritional status.^7,16–20^

Relative to children recommended treatment under the ABCD-learned rule, children prescribed treatment differed with respect to socioeconomic and clinical factors. Clinicians often have limited diagnostic information available when treating children with diarrheal illness, thus prescribing decisions may be shaped by non-specific clinical characteristics and practical considerations beyond the illness itself—such as a family’s ability to afford treatment or the likelihood a child will return for follow-up care.^14,15^ Effects observed in EFGH may be conservative since therapy was not directly observed.^9^ In contrast, ABCD-learned rules were derived from an RCT in which therapy was directly observed,^16^ thus ABCD-learned rules reflect real-world clinical practice where therapy cannot be guaranteed by prescription and improving their potential application to routine care.

While personalized rules could improve treatment outcomes, researchers must consider their feasibility of implementation. A previous study developed a clinical prediction rule incorporating two variables (age and caregiver-reported bloody stool) and identified three times more *Shigella* diarrhea cases compared to current symptom-based guidelines.^13^ In contrast, the machine-learned rules presented here require integration of multiple covariates, including data which may not be routinely available at point-of-care. Rules may also increase clinician burden for modest effects. Further challenges arise in translating multi-outcome analyses into a single actionable guideline, particularly when the rules yield conflicting treatment recommendations for the same patient. Prioritization requires clinical and ethical judgment, as well as standardized frameworks for reporting and comparing rules. In addition, while EFGH included multiple country sites with heterogeneity in child characteristics, site selection for elevated *Shigella* burden may limit generalizability to other settings. In summary, rules presented here are best understood as proof of concept, while meaningful clinical implementation would require additional work in simplification, validation, and stakeholder engagement.

Targeted treatment strategies can improve access for children not currently indicated for antibiotic treatment while limiting overuse that could contribute to resistance. This work demonstrated generalizability of a trial-learned rule for diarrhea duration, with no benefit observed for longer-term outcomes.

## Acknowledgements

We thank the participating families and the ABCD study team for their valuable contributions.

## Author contributions

AO, SK, AC, DB, and ERM were involved in the study’s conceptualization and methodology development. AO conducted the analysis using software code adapted from AC and DB. AO and ERM drafted the initial manuscript and coordinated revisions. All authors contributed to the interpretation of the findings. All authors reviewed and revised the manuscript and approved the final version.

## Data availability

Code to replicate the application of ABCD-learned rules to EFGH and for development of EFGH-learned rules is available at https://github.com/aolmsted3/otr-generalizability. Code and instructions for using the ‘drotr’ package under version 1.0.0 used for analyses is available at https://github.com/allicodi/drotr/. The EFGH de-identified and anonymized dataset is published online at https://search.vivli.org/doiLanding/studies/PR00011860/isLanding.

## References

1. GBD 2016 Diarrhoeal Disease Collaborators. Estimates of the global, regional, and national morbidity, mortality, and aetiologies of diarrhoea in 195 countries: a systematic analysis for the Global Burden of Disease Study 2016. Lancet Infect Dis. 2018;18(11):1211-1228. doi:10.1016/S1473-3099(18)30362-1

2. Pavlinac PB, Platts-Mills JA, Liu J, et al. Azithromycin for Bacterial Watery Diarrhea: A Reanalysis of the AntiBiotics for Children With Severe Diarrhea (ABCD) Trial Incorporating Molecular Diagnostics. J Infect Dis. 2024;229(4):988–998. doi:10.1093/infdis/jiad252

3. World Health Organization. Guideline: Updates on the Management of Severe Acute Malnutrition in Infants and Children. World Health Organization; 2013. https://www.who.int/publications/i/item/9789241506328

4. Platts-Mills JA, Liu J, Rogawski ET, et al. Use of quantitative molecular diagnostic methods to assess the aetiology, burden, and clinical characteristics of diarrhoea in children in low-resource settings: a reanalysis of the MAL-ED cohort study. Lancet Glob Health. 2018;6(12):e1309–e1318. doi:10.1016/S2214-109X(18)30349-8

5. Sulis G, Adam P, Nafade V, et al. Antibiotic prescription practices in primary care in low- and middle-income countries: A systematic review and meta-analysis. PLoS Med. 2020;17(6):e1003139. doi:10.1371/journal.pmed.1003139

6. World Health Organization. Antimicrobial Resistance and Primary Health Care. World Health Organization; 2018. https://iris.who.int/handle/10665/326454

7. Kim SS, Codi A, Platts-Mills JA, et al. Personalized azithromycin treatment rules for children with watery diarrhea using machine learning. Nat Commun. 2025;16(1):5968. doi:10.1038/s41467-025-60682-9

8. The ABCD study team. A double-blind placebo-controlled trial of azithromycin to reduce mortality and improve growth in high-risk young children with non-bloody diarrhoea in low resource settings: the Antibiotics for Children with Diarrhoea (ABCD) trial protocol. Trials. 2020;21(1):71. doi:10.1186/s13063-019-3829-y

9. Atlas HE, Conteh B, Islam MT, et al. Diarrhea Case Surveillance in the Enterics for Global Health *Shigella* Surveillance Study: Epidemiologic Methods. Open Forum Infect Dis. 2024;11(Supplement_1):S6-S16. doi:10.1093/ofid/ofad664

10. World Health Organization. WHO Child Growth Standards: Training Course on Child Growth Assessment. World Health Organization; 2008. https://www.who.int/publications/i/item/9789241595070

11. World Health Organization. Length/Height-for-Age, Weight-for-Age, Weight-for-Length, Weight-for-Height and Body Mass Index-for-Age: Methods and Development. (Onis M de, ed.). WHO Press; 2006. https://www.who.int/publications/i/item/924154693X

12. Codi A, Kim S, McQuade ER, Benkeser D. Machine learning for estimating and comparing clinical rules for treating diarrheal illness with antibiotics. MedRxiv Prepr Serv Health Sci. Preprint posted online January 12, 2025:2025.01.10.25320357. doi:10.1101/2025.01.10.25320357

13. Ahmed SM, Brintz BJ, Pavlinac PB, et al. Clinical Prediction Rule to Guide Diagnostic Testing for *Shigellosis* and Improve Antibiotic Stewardship for Pediatric Diarrhea. Open Forum Infect Dis. 2023;10(3):ofad119. doi:10.1093/ofid/ofad119

14. Ardillon A, Ramblière L, Kermorvant-Duchemin E, et al. Inappropriate antibiotic prescribing and its determinants among outpatient children in 3 low- and middle-income countries: A multicentric community-based cohort study. PLOS Med. 2023;20(6):e1004211. doi:10.1371/journal.pmed.1004211

15. Paredes P, De La Peña M, Flores-Guerra E, Diaz J, Trostle J. Factors influencing physicians’ prescribing behaviour in the treatment of childhood diarrhoea: Knowledge may not be the clue. Soc Sci Med. 1996;42(8):1141–1153. doi:10.1016/0277-9536(95)00387-8

16. Ahmed T, Chisti MJ, Rahman MW, et al. Effect of 3 Days of Oral Azithromycin on Young Children With Acute Diarrhea in Low-Resource Settings: A Randomized Clinical Trial. JAMA Netw Open. 2021;4(12):e2136726. doi:10.1001/jamanetworkopen.2021.36726

17. Kotloff KL, Nataro JP, Blackwelder WC, et al. Burden and aetiology of diarrhoeal disease in infants and young children in developing countries (the Global Enteric Multicenter Study, GEMS): a prospective, case-control study. The Lancet. 2013;382(9888):209–222. doi:10.1016/S0140-6736(13)60844-2

18. GBD 2023 Diarrhoeal Disease and Enteric Infectious Diseases Collaborators. Global burden of enteric infectious diseases, diarrhoeal diseases, and corresponding aetiologies, 1990-2023: a systematic analysis for the Global Burden of Disease Study 2023. Lancet Infect Dis. Published online June 2, 2026:S1473-3099(26)00194-5. doi:10.1016/S1473-3099(26)00194-5

19. Psaki S, Bhutta ZA, Ahmed T, et al. Household food access and child malnutrition: results from the eight-country MAL-ED study. Popul Health Metr. 2012;10(1):24. doi:10.1186/1478-7954-10-24

20. Keenan JD, Bailey RL, West SK, et al. Azithromycin to Reduce Childhood Mortality in Sub-Saharan Africa. N Engl J Med. 2018;378(17):1583–1592. doi:10.1056/NEJMoa1715474

