## Supplemental Material for "Generalizability and impact of machine-learned antibiotic treatment rules for children with watery diarrhea in low-resource settings"

#### Contents


**Supplemental Figures** ... 2

- Supplemental Figure 1. Average antibiotic treatment effects by ABCD-learned rule recommendation, applied in ABCD (adapted from Kim et al., 2025) ... 2
- Supplemental Figure 2. Proportion of children recommended antibiotic treatment and average treatment effects by recommendation group under varied thresholds for ABCD-learned rules ... 3
- Supplemental Figure 3. Proportion of children recommended antibiotic treatment and average treatment effects by recommendation group under varied thresholds for EFGH-learned rules ... 4
- Supplemental Figure 4. Average effects by antibiotic treatment category among children enrolled in EFGH ... 5
- Supplemental Figure 5. Average treatment effects and proportion of children treated under ABCD-learned antibiotic treatment rules, restricted by trial enrollment criteria ... 6

**Supplemental Tables** ... 7

- Supplemental Table 1. Characteristics of children with watery diarrhea included in the analytic sample to assess generalizability of antibiotic treatment rules to Enterics for Global Health (EFGH) multicenter surveillance study (N=8515) ... 7
- Supplemental Table 2. Characteristics of children with watery diarrhea enrolled in Enterics for Global Health (EFGH) multicenter surveillance study, by machine-learned personalized treatment rules or clinician-prescribed antibiotic treatment for day 90 hospitalization or death (N=8515) ... 9
- Supplemental Table 3. Characteristics of children with watery diarrhea enrolled in Enterics for Global Health (EFGH) multicenter surveillance study, by machine-learned personalized treatment rules or clinician-prescribed antibiotic treatment for day 90 length-for-age z-score (N=8515) ... 12
- Supplemental Table 4. Antibiotic treatment effects by machine-learned personalized treatment rule recommendation or clinician-prescribed treatment decision (95% CI) ... 15

### Supplemental Figures

Supplemental Figure 1. Average antibiotic treatment effects by ABCD-learned rule recommendation, applied in ABCD (adapted from Kim et al., 2025)

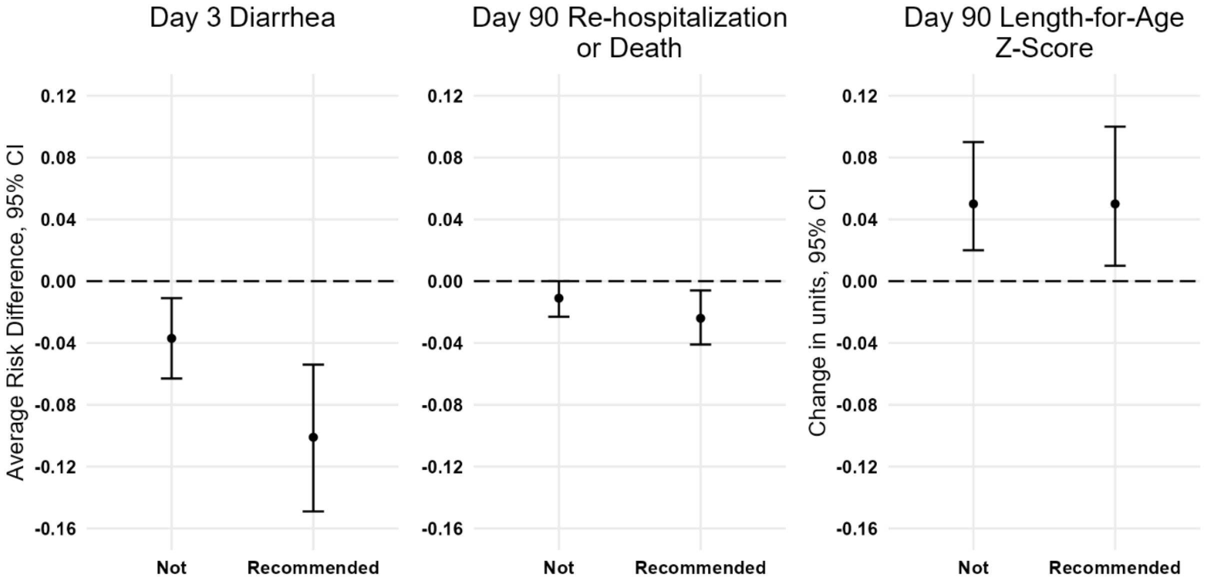


**Alt text:** Personalized antibiotic treatment rules were developed using trial data from AntiBiotics for Children with severe Diarrhea (ABCD). This figure illustrates effects from the original trial. Average child-level expected benefit of azithromycin treatment is presented by treatment recommendation under each rule with respect to three outcomes (day 3 diarrhea, day 90 re-hospitalization or death, and day 90 change in length-for-age z-score).

Supplemental Figure 2. Proportion of children recommended antibiotic treatment and average treatment effects by recommendation group under varied thresholds for ABCD-learned rules

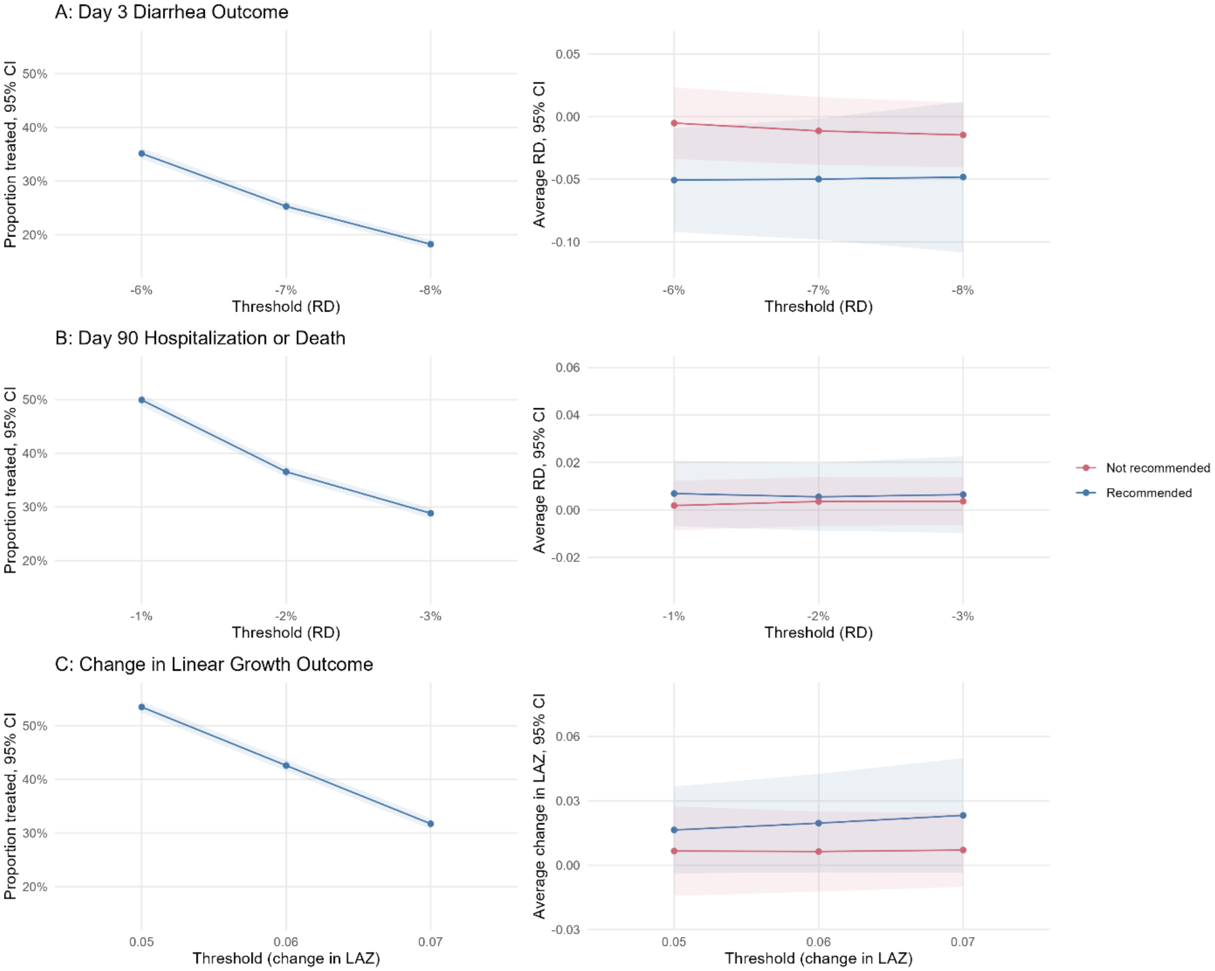


Abbreviation: Risk difference (RD); Confidence interval (CI); Length-for-age z-score (LAZ)

**Alt text:** The proportion of children recommended treatment and the average child-level expected benefit by recommended treatment group under ABCD-learned rules for day 3 diarrhea, day 90 hospitalization or death, and day 90 change in length-for-age z-score are estimated at each threshold value, with 95% CI.

Supplemental Figure 3. Proportion of children recommended antibiotic treatment and average treatment effects by recommendation group under varied thresholds for EFGH-learned rules

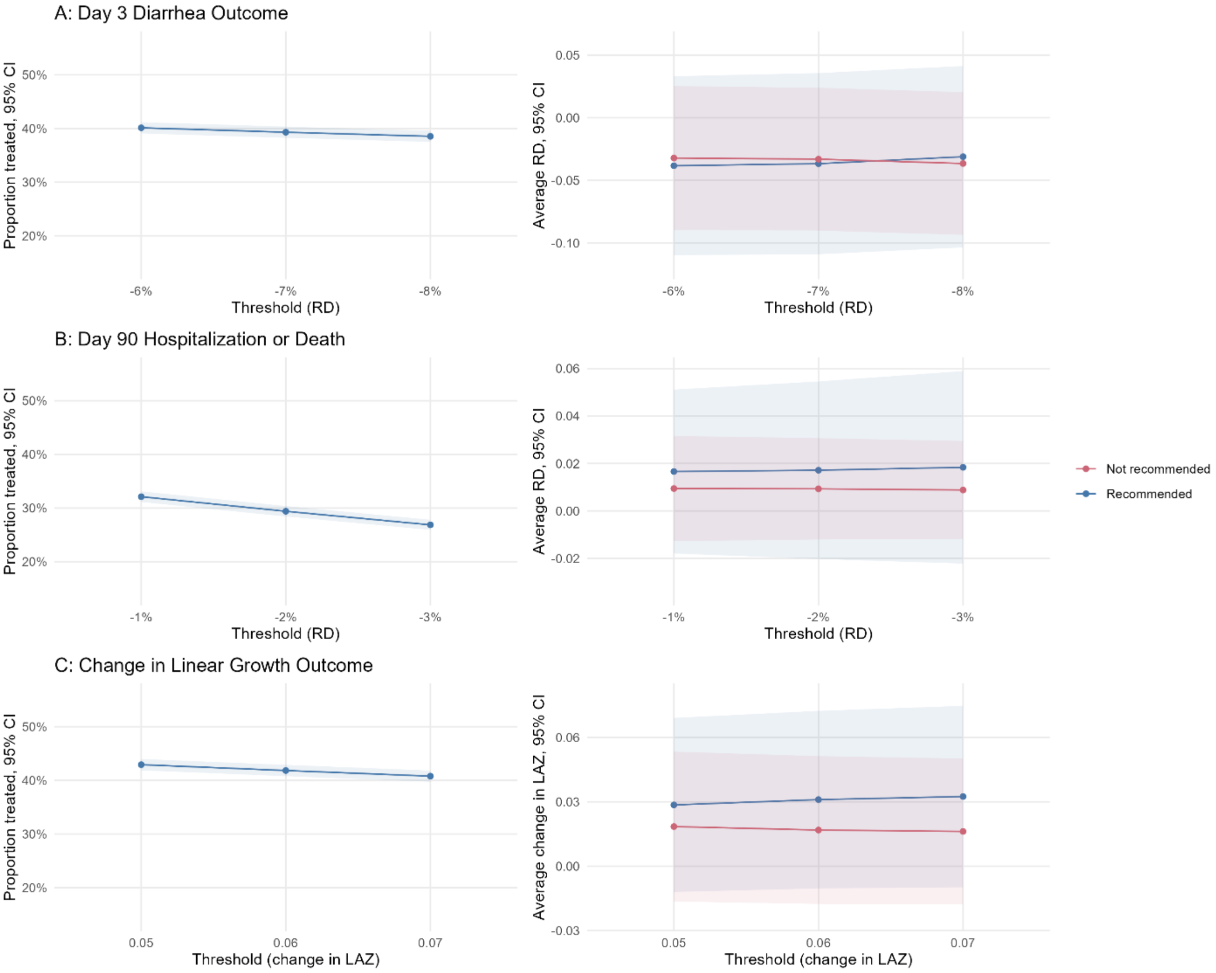


Abbreviation: Risk difference (RD); Confidence interval (CI); Length-for-age z-score (LAZ)

**Alt text:** The proportion of children recommended treatment and the average child-level expected benefit for those recommended treatment under EFGH-learned rules for day 3 diarrhea, day 90 hospitalization or death, and day 90 change in length-for-age z-score are estimated at each threshold value, with 95% CI.

Supplemental Figure 4. Average effects by antibiotic treatment category among children enrolled in EFGH

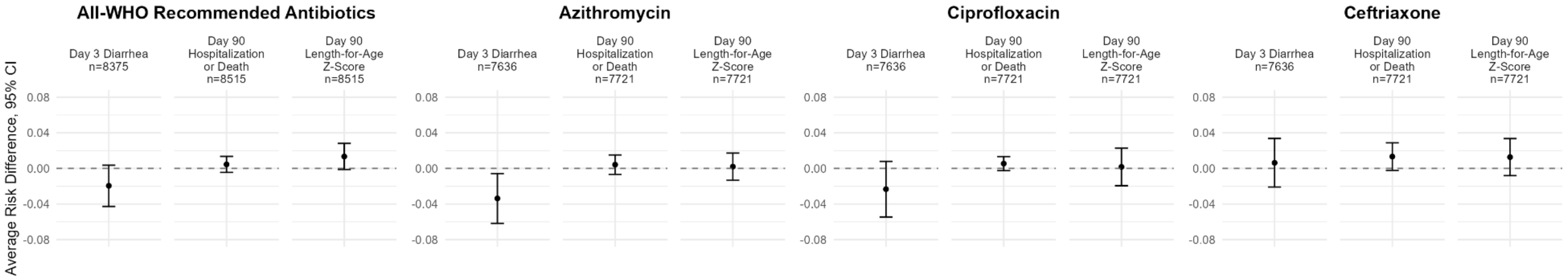



**Alt text:** Average treatment effects for Enterics for Global Health (EFGH) were calculated for each antibiotic group by comparing the difference in the average child-level expected benefit if all children were treated to no children treated, with respect to each outcome. Data were identified such that children who were prescribed WHO-recommended antibiotics during enrollment or at light contact visit were considered treated for outcomes of day 90 hospitalization or death and change in length-for-age z-score, and children prescribed antibiotics during enrollment were considered treated for the day 3 diarrhea. Additional restrictions were applied for data identified under specific antibiotic treatments groups and included only children to whom no other WHO-recommended antibiotics were prescribed (e.g., for average treatment effects of azithromycin, only data from children prescribed azithromycin or no WHO-recommended antibiotics were used for identification). The sample size per antibiotic treatment category and outcome are listed under each corresponding header. Pivmecillinam was not considered for average treatment effects analysis given the small number of children prescribed this drug (<2%). Day 90 length-for-age z-score is plotted as change in units with 95% CI.

Supplemental Figure 5. Average treatment effects in EFGH under ABCD-learned antibiotic treatment rules, restricted by ABCD trial enrollment criteria

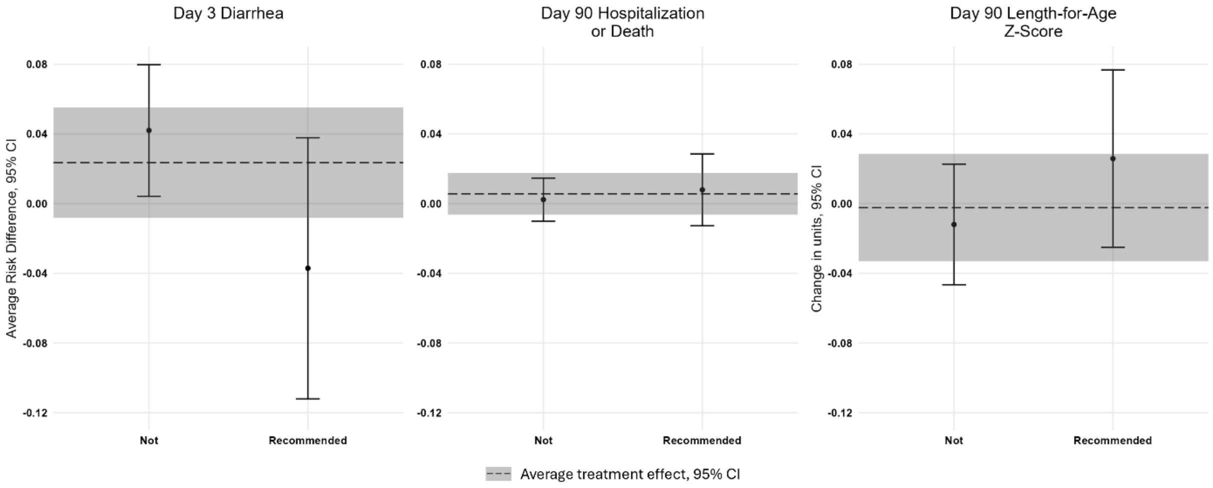


**Alt text:** The average child-level expected benefit is estimated for those recommended and not recommended treatment for each outcome with 95% CI. The gray shading represents average treatment effect (i.e., effects under universal treatment of children with watery diarrhea).

### Supplemental Tables

Supplemental Table 1. Characteristics of children with watery diarrhea included in the analytic sample to assess generalizability of antibiotic treatment rules to Enterics for Global Health (EFGH) multicenter surveillance study (N=8515)

| | **Overall<br>(N=8515)**<br><br>N (Col %); Mean (SD) |
|---|---|
| **Bacterially attributed diarrhea** | 2365 (27.8%) |
| **Bacterial etiology** | |
| *Aeromonas* | 2 (0.0%) |
| *Campylobacter jejuni/C. coli* | 179 (2.1%) |
| *Salmonella* | 72 (0.8%) |
| *Shigella*/EIEC | 1447 (17.0%) |
| ST-ETEC | 850 (10.0%) |
| Typical EPEC (*bfpA*) | 104 (1.2%) |
| *Vibrio cholerae* | 60 (0.7%) |
| **Age (months)** | 15.6 (7.4) |
| **Female sex** | 3868 (45.4%) |
| **Study site** | |
| Bangladesh | 1102 (12.9%) |
| Kenya | 1310 (15.4%) |
| Malawi | 1307 (15.3%) |
| Mali | 1328 (15.6%) |
| Pakistan | 1282 (15.1%) |
| Peru | 988 (11.6%) |
| The Gambia | 1198 (14.1%) |
| **SES quintile** | |
| First (lower) | 1370 (16.1%) |
| Second | 2435 (28.6%) |
| Third | 2374 (27.9%) |
| Fourth | 1589 (18.7%) |
| Fifth (higher) | 747 (8.8%) |
| **No. children <5 years in household** | 2.4 (2.4) |
| **Mother’s education level** | |
| Less than secondary school or Koranic school only | 4410 (51.8%) |
| Some secondary school or higher | 4105 (48.2%) |
| **Source of household drinking water** | |
| Improved | 7987 (93.8%) |
| Unimproved | 193 (2.3%) |
| Surface water | 335 (3.9%) |

| | |
|---|---|
| **Household sanitation level** | |
| Improved | 6957 (81.7%) |
| Unimproved | 1545 (18.1%) |
| Open defecation | 13 (0.2%) |
| **Length-for-age z-score** | -1.20 (1.2) |
| **Weight-for-age z-score** | -1.06 (1.3) |
| **Weight-for-length z-score** | -0.59 (1.3) |
| **Middle-upper arm circumference** | 14.0 (1.3) |
| **Presence of comorbid condition**[a] | 2997 (35.2%) |
| **No. loose stools in previous 24 h** | 6.1 (3.0) |
| **Dehydration status** | |
| None | 6403 (75.2%) |
| Some | 2045 (24.0%) |
| Severe | 67 (0.8%) |
| **Vomit during illness** | 3259 (38.3%) |
| **Fever during illness** | 4772 (56.0%) |
| **Rotavirus season** | 3526 (41.4%) |

[a]Presence of comorbid conditions were assessed by provider upon enrollment and included active bacterial or other infections as well as underlying conditions. The most common conditions recorded overall were upper respiratory tract infections (19.4%), malaria (6.2%), and anemia (3.6%).

Supplemental Table 2. Characteristics of children with watery diarrhea enrolled in Enterics for Global Health (EFGH) multicenter surveillance study, by machine-learned personalized treatment rules or clinician-prescribed antibiotic treatment for day 90 hospitalization or death (N=8515)

| | **ABCD-Learned Rules**[a] | | **Clinician-prescribed antibiotic treatment** | | **EFGH-Learned Rules**[a] | |
|---|---|---|---|---|---|---|
| | **Not Recommended (n=5479, 64%)**<br>N (Col %); Mean (SD) | **Recommended (n=3036, 36%)**<br>N (Col %); Mean (SD) | **Untreated (n=5963, 70%)**<br>N (Col %); Mean (SD) | **Treated (n=2552, 30%)**<br>N (Col %); Mean (SD) | **Not Recommended (n=6402, 75%)**<br>N (Col %); Mean (SD) | **Recommended (n=2113, 25%)**<br>N (Col %); Mean (SD) |
| **Bacterially attributed diarrhea** | 1334 (56%) | 1031 (44%) | 1428 (60%) | 937 (40%) | 1684 (71%) | 681 (29%) |
| **Bacterial etiology** | | | | | | |
| *Aeromonas* | 0 (0%) | 2 (100%) | 1 (50%) | 1 (50%) | 2 (100%) | 0 (0%) |
| *Campylobacter jejuni/C. coli* | 132 (74%) | 47 (26%) | 92 (51%) | 87 (49%) | 130 (73%) | 49 (27%) |
| *Salmonella* | 49 (68%) | 23 (32%) | 44 (61%) | 28 (39%) | 54 (75%) | 18 (25%) |
| *Shigella*/EIEC | 715 (49%) | 732 (51%) | 838 (58%) | 609 (42%) | 1043 (72%) | 404 (28%) |
| ST-ETEC | 537 (63%) | 313 (37%) | 553 (65%) | 297 (35%) | 555 (65%) | 295 (35%) |
| Typical EPEC (*bfpA*) | 52 (50%) | 52 (50%) | 56 (54%) | 48 (46%) | 81 (78%) | 23 (22%) |
| *Vibrio cholerae* | 27 (45%) | 33 (55%) | 24 (40%) | 36 (60%) | 48 (80%) | 12 (20%) |
| **Age (months)** | 16.2 (7.8) | 14.5 (6.4) | 15.7 (7.4) | 15.3 (7.4) | 15.3 (7.3) | 16.5 (7.6) |
| **Female sex** | 2503 (65%) | 1365 (35%) | 2721 (70%) | 1147 (30%) | 2881 (74%) | 987 (26%) |
| **Study site** | | | | | | |
| Bangladesh | 766 (70%) | 336 (30%) | 176 (16%) | 926 (84%) | 755 (69%) | 347 (31%) |
| Kenya | 884 (67%) | 426 (33%) | 1071 (82%) | 239 (18%) | 921 (70%) | 389 (30%) |
| Malawi | 1000 (77%) | 307 (23%) | 1245 (95%) | 62 (4.7%) | 1038 (79%) | 269 (21%) |
| Mali | 823 (62%) | 505 (38%) | 536 (40%) | 792 (60%) | 1086 (82%) | 242 (18%) |
| Pakistan | 841 (66%) | 441 (34%) | 864 (67%) | 418 (33%) | 1015 (79%) | 267 (21%) |
| Peru | 615 (62%) | 373 (38%) | 933 (94%) | 55 (5.6%) | 842 (85%) | 146 (15%) |
| The Gambia | 550 (46%) | 648 (54%) | 1138 (95%) | 60 (5.0%) | 745 (62%) | 453 (38%) |

| | | | | | | |
|---|---|---|---|---|---|---|
| **SES quintile** | | | | | | |
| First | 702 (51%) | 668 (49%) | 1128 (82%) | 242 (18%) | 1109 (81%) | 261 (19%) |
| Second | 1807 (74%) | 628 (26%) | 1927 (79%) | 508 (21%) | 1926 (79%) | 509 (21%) |
| Third | 1489 (63%) | 885 (37%) | 1659 (70%) | 715 (30%) | 1739 (73%) | 635 (27%) |
| Fourth | 999 (63%) | 590 (37%) | 934 (59%) | 655 (41%) | 1206 (76%) | 383 (24%) |
| Fifth | 482 (65%) | 265 (35%) | 315 (42%) | 432 (58%) | 422 (56%) | 325 (44%) |
| **No. children <5 years in household** | 2.1 (1.9) | 3.1 (3.0) | 2.5 (2.5) | 2.3 (2.2) | 2.3 (2.0) | 3.0 (3.3) |
| **Mother’s education level** | | | | | | |
| Less than secondary school or Koranic school only | 2751 (62%) | 1659 (38%) | 3050 (69%) | 1360 (31%) | 3421 (78%) | 989 (22%) |
| Some secondary school or higher | 2728 (66%) | 1377 (34%) | 2913 (71%) | 1192 (29%) | 2981 (73%) | 1124 (27%) |
| **Source of household drinking water** | | | | | | |
| Improved | 5142 (64%) | 2845 (36%) | 5519 (69%) | 2468 (31%) | 6104 (76%) | 1883 (24%) |
| Unimproved | 110 (57%) | 83 (43%) | 166 (86%) | 27 (14%) | 136 (70%) | 57 (30%) |
| Surface water | 227 (68%) | 108 (32%) | 278 (83%) | 57 (17%) | 162 (48%) | 173 (52%) |
| **Household sanitation level** | | | | | | |
| Improved | 4498 (65%) | 2459 (35%) | 4611 (66%) | 2346 (34%) | 5074 (73%) | 1883 (27%) |
| Unimproved | 973 (63%) | 572 (37%) | 1342 (87%) | 203 (13%) | 1316 (85%) | 229 (15%) |
| Open defecation | 8 (62%) | 5 (38%) | 10 (77%) | 3 (23%) | 12 (92%) | 1 (7.7%) |
| **Length-for-age z-score** | -1.18 (1.2) | -1.22 (1.3) | -1.20 (1.2) | -1.20 (1.2) | -1.27 (1.2) | -0.96 (1.3) |
| **Weight-for-age z-score** | -0.90 (1.2) | -1.34 (1.2) | -1.00 (1.2) | -1.19 (1.2) | -1.08 (1.2) | -1.00 (1.3) |
| **Weight-for-length z-score** | -0.38 (1.2) | -0.97 (1.3) | -0.51 (1.3) | -0.77 (1.2) | -0.56 (1.2) | -0.69 (1.3) |
| **Middle-upper arm circumference** | 14.1 (1.2) | 13.6 (1.3) | 14.1 (1.3) | 13.7 (1.2) | 13.9 (1.2) | 14.1 (1.3) |
| **Comorbid condition** | 1832 (61%) | 1165 (39%) | 2455 (82%) | 542 (18%) | 2020 (67%) | 977 (33%) |
| **No. loose stools in previous 24 h** | 6.0 (3.0) | 6.2 (3.0) | 5.7 (2.4) | 7.0 (3.9) | 5.9 (2.5) | 6.8 (4.1) |
| **Dehydration status** | | | | | | |
| None | 4315 (67%) | 2088 (33%) | 4324 (68%) | 2079 (32%) | 4807 (75%) | 1596 (25%) |
| Some | 1119 (55%) | 926 (45%) | 1606 (79%) | 439 (21%) | 1549 (76%) | 496 (24%) |
| Severe | 45 (67%) | 22 (33%) | 33 (49%) | 34 (51%) | 46 (69%) | 21 (31%) |
| **Vomit during illness** | 1060 (33%) | 2199 (67%) | 2358 (72%) | 901 (28%) | 1950 (60%) | 1309 (40%) |
| **Fever during illness** | 2787 (58%) | 1985 (42%) | 3445 (72%) | 1327 (28%) | 3377 (71%) | 1395 (29%) |
| **Rotavirus season** | 2307 (65%) | 1219 (35%) | 2581 (73%) | 945 (27%) | 2668 (76%) | 858 (24%) |

[a]Treatment recommendation is based on the median of five seeds for ABCD-learned and EFGH-Learned treatment rules for day 90 hospitalization or death.

Supplemental Table 3. Characteristics of children with watery diarrhea enrolled in Enterics for Global Health (EFGH) multicenter surveillance study, by machine-learned personalized treatment rules or clinician-prescribed antibiotic treatment for day 90 length-for-age z-score (N=8515)

| | **ABCD-Learned Rules**[a] | | **Clinician-prescribed antibiotic treatment** | | **EFGH-Learned Rules**[a] | |
|---|---|---|---|---|---|---|
| | **Not Recommended (n=4910, 58%)**<br>N (Col %); Mean (SD) | **Recommended (n=3605, 42%)**<br>N (Col %); Mean (SD) | **Untreated (n=5963, 70%)**<br>N (Col %); Mean (SD) | **Treated (n=2552, 30%)**<br>N (Col %); Mean (SD) | **Not Recommended (n=5188, 61%)**<br>N (Col %); Mean (SD) | **Recommended (n=3327, 39%)**<br>N (Col %); Mean (SD) |
| **Bacterially attributed diarrhea** | 1093 (46%) | 1272 (54%) | 1428 (60%) | 937 (40%) | 1496 (63%) | 869 (37%) |
| **Bacterial etiology** | | | | | | |
| *Aeromonas* | 1 (50%) | 1 (50%) | 1 (50%) | 1 (50%) | 0 (0%) | 2 (100%) |
| *Campylobacter jejuni/C. coli* | 89 (50%) | 90 (50%) | 92 (51%) | 87 (49%) | 72 (40%) | 107 (60%) |
| *Salmonella* | 23 (32%) | 49 (68%) | 44 (61%) | 28 (39%) | 40 (56%) | 32 (44%) |
| *Shigella*/EIEC | 593 (41%) | 854 (59%) | 838 (58%) | 609 (42%) | 927 (64%) | 520 (36%) |
| ST-ETEC | 429 (50%) | 421 (50%) | 553 (65%) | 297 (35%) | 569 (67%) | 281 (33%) |
| Typical EPEC (*bfpA*) | 57 (55%) | 47 (45%) | 56 (54%) | 48 (46%) | 63 (61%) | 41 (39%) |
| *Vibrio cholerae* | 48 (80%) | 12 (20%) | 24 (40%) | 36 (60%) | 35 (58%) | 25 (42%) |
| **Age (months)** | 16.3 (7.7) | 14.6 (6.9) | 15.7 (7.4) | 15.3 (7.4) | 16.8 (7.5) | 13.7 (6.8) |
| **Female sex** | 2037 (53%) | 1831 (47%) | 2721 (70%) | 1147 (30%) | 2290 (59%) | 1578 (41%) |
| **Study site** | | | | | | |
| Bangladesh | 593 (54%) | 509 (46%) | 176 (16%) | 926 (84%) | 761 (69%) | 341 (31%) |
| Kenya | 951 (73%) | 359 (27%) | 1071 (82%) | 239 (18%) | 715 (55%) | 595 (45%) |
| Malawi | 738 (56%) | 569 (44%) | 1245 (95%) | 62 (4.7%) | 940 (72%) | 367 (28%) |
| Mali | 553 (42%) | 775 (58%) | 536 (40%) | 792 (60%) | 756 (57%) | 572 (43%) |
| Pakistan | 756 (59%) | 526 (41%) | 864 (67%) | 418 (33%) | 767 (60%) | 515 (40%) |
| Peru | 810 (82%) | 178 (18%) | 933 (94%) | 55 (5.6%) | 535 (54%) | 453 (46%) |
| The Gambia | 509 (42%) | 689 (58%) | 1138 (95%) | 60 (5.0%) | 714 (60%) | 484 (40%) |

| | | | | | | |
|---|---|---|---|---|---|---|
| **SES quintile** | | | | | | |
| First | 1072 (78%) | 298 (22%) | 1128 (82%) | 242 (18%) | 722 (53%) | 648 (47%) |
| Second | 1251 (51%) | 1184 (49%) | 1927 (79%) | 508 (21%) | 1408 (58%) | 1027 (42%) |
| Third | 1110 (47%) | 1264 (53%) | 1659 (70%) | 715 (30%) | 1612 (68%) | 762 (32%) |
| Fourth | 956 (60%) | 633 (40%) | 934 (59%) | 655 (41%) | 973 (61%) | 616 (39%) |
| Fifth | 521 (70%) | 226 (30%) | 315 (42%) | 432 (58%) | 473 (63%) | 274 (37%) |
| **No. children <5 years in household** | 2.2 (2.1) | 2.8 (2.7) | 2.5 (2.5) | 2.3 (2.2) | 2.4 (2.2) | 2.5 (2.7) |
| **Mother’s education level** | | | | | | |
| Less than secondary school or Koranic school only | 2374 (54%) | 2036 (46%) | 3050 (69%) | 1360 (31%) | 2729 (62%) | 1681 (38%) |
| Some secondary school or higher | 2536 (62%) | 1569 (38%) | 2913 (71%) | 1192 (29%) | 2459 (60%) | 1646 (40%) |
| **Source of household drinking water** | | | | | | |
| Improved | 4515 (57%) | 3472 (43%) | 5519 (69%) | 2468 (31%) | 4944 (62%) | 3043 (38%) |
| Unimproved | 146 (76%) | 47 (24%) | 166 (86%) | 27 (14%) | 84 (44%) | 109 (56%) |
| Surface water | 249 (74%) | 86 (26%) | 278 (83%) | 57 (17%) | 160 (48%) | 175 (52%) |
| **Household sanitation level** | | | | | | |
| Improved | 3876 (56%) | 3081 (44%) | 4611 (66%) | 2346 (34%) | 4225 (61%) | 2732 (39%) |
| Unimproved | 1022 (66%) | 523 (34%) | 1342 (87%) | 203 (13%) | 955 (62%) | 590 (38%) |
| Open defecation | 12 (92%) | 1 (7.7%) | 10 (77%) | 3 (23%) | 8 (62%) | 5 (38%) |
| **Length-for-age z-score** | -1.32 (1.2) | -1.03 (1.2) | -1.20 (1.2) | -1.20 (1.2) | -1.40 (1.2) | -0.88 (1.2) |
| **Weight-for-age z-score** | -1.08 (1.2) | -1.03 (1.3) | -1.00 (1.2) | -1.19 (1.2) | -1.18 (1.2) | -0.87 (1.3) |
| **Weight-for-length z-score** | -0.53 (1.2) | -0.67 (1.3) | -0.51 (1.3) | -0.77 (1.2) | -0.62 (1.2) | -0.54 (1.4) |
| **Middle-upper arm circumference** | 14.0 (1.3) | 13.9 (1.2) | 14.1 (1.3) | 13.7 (1.2) | 14.0 (1.2) | 14.0 (1.3) |
| **Comorbid condition** | 1910 (64%) | 1087 (36%) | 2455 (82%) | 542 (18%) | 1880 (63%) | 1117 (37%) |
| **No. loose stools in previous 24 h** | 6.1 (3.2) | 6.0 (2.7) | 5.7 (2.4) | 7.0 (3.9) | 6.2 (3.2) | 5.9 (2.7) |
| **Dehydration status** | | | | | | |
| None | 3160 (49%) | 3243 (51%) | 4324 (68%) | 2079 (32%) | 4155 (65%) | 2248 (35%) |
| Some | 1698 (83%) | 347 (17%) | 1606 (79%) | 439 (21%) | 1003 (49%) | 1042 (51%) |
| Severe | 52 (78%) | 15 (22%) | 33 (49%) | 34 (51%) | 30 (45%) | 37 (55%) |
| **Vomit during illness** | 2760 (85%) | 499 (15%) | 2358 (72%) | 901 (28%) | 2010 (62%) | 1249 (38%) |
| **Fever during illness** | 2944 (62%) | 1828 (38%) | 3445 (72%) | 1327 (28%) | 2723 (57%) | 2049 (43%) |
| **Rotavirus season** | 2094 (59%) | 1432 (41%) | 2581 (73%) | 945 (27%) | 2154 (61%) | 1372 (39%) |

[a]Treatment recommendation is based on the median of five seeds for ABCD-learned and EFGH-Learned treatment rules for day 90 change in length-for-age z-score.

Supplemental Table 4. Antibiotic treatment effects by machine-learned personalized treatment rule recommendation or clinician-prescribed treatment decision (95% CI)

| | Proportion Treated | Average Benefit among Recommended[a] for Treatment | Average Benefit among Not Recommended[a] for Treatment | Difference in Average Benefit Among Recommended[a] vs Not | Average Benefit of Treatment Rule |
|---|---|---|---|---|---|
| **Day 3 Diarrhea** | | | | | |
| **ABCD-learned** | 25.3% (24.3%, 26.2%) | -5.0% (-9.8%, -0.2%) | -1.1% (-3.8%, 1.6%) | -3.9% (-9.4%, 1.7%) | -1.2% (-2.5%, 0.0%) |
| **Clinician-prescribed** | 28.8% (27.8%, 29.8%) | -1.3% (-8.9%, 6.3%) | -2.3% (-4.0%, -0.6%) | 1.0% (-6.8%, 8.8%) | -0.4% (-2.6%, 1.8%) |
| **EFGH-learned** | 39.3% (38.3%, 40.3%) | -3.7% (-10.9%, 3.6%) | -3.3% (-9.0%, 2.4%) | -0.4% (-9.6%, 8.8%) | -1.2% (-4.1%, 1.7%) |
| **Day 90 Hospitalization or Death** | | | | | |
| **ABCD-learned** | 36.6% (35.6%, 37.6%) | 0.5% (-0.9%, 2.0%) | 0.4% (-0.7%, 1.4%) | 0.2% (-1.6%, 2.0%) | 0.2% (-0.3%, 0.8%) |
| **Clinician-prescribed** | 30.0% (29.0%, 30.9%) | 1.0% (-1.6%, 3.6%) | 0.2% (-0.3%, 0.7%) | 0.8% (-1.9%, 3.5%) | 0.3% (-0.5%, 1.1%) |
| **EFGH-learned** | 29.4% (28.4%, 30.4%) | 1.7% (-2.0%, 5.5%) | 0.9% (-1.2%, 3.1%) | 0.8% (-3.5%, 5.1%) | 0.5% (-0.6%, 1.6%) |
| **Day 90 Change in Linear Growth (units)** | | | | | |
| **ABCD-learned** | 42.6% (41.5%, 43.6%) | 0.02 (0.00, 0.04) | 0.01 (-0.01, 0.02) | 0.01 (-0.02, 0.04) | 0.01 (0.00, 0.02) |
| **Clinician-prescribed** | 30.0% (29.0%, 30.9%) | 0.02 (-0.02, 0.06) | 0.01 (0.00, 0.02) | 0.01 (-0.03, 0.05) | 0.01 (-0.01, 0.02) |
| **EFGH-learned** | 41.8% (40.8%, 42.9%) | 0.03 (-0.01, 0.07) | 0.02 (-0.02, 0.05) | 0.01 (-0.04, 0.07) | 0.01 (0.00, 0.03) |

[a]Treatment recommendation by ABCD- or EFGH- machine-learned rule, or clinician-prescribed treatment in EFGH.
